# Context-Aware Hematological Intelligence: II. Disease-Mediated Remodeling of Anemia in Chronic Kidney Disease

**DOI:** 10.64898/2026.12.16.26370632

**Authors:** Aakash Adhya, Nilotpal Banerjee, Prathit Chatterjee

## Abstract

Anemia and Chronic Kidney Disease (CKD) frequently coexist, but the extent to which their demographic patterns, predictive determinants and associated biomarker relationships vary across kidney function categories remains unclear. Using statistical and machine-learning models with hematological, biochemical, and clinical covariates, we analyzed 15,995 adults across three NHANES cycles to evaluate anemia and biomarker architecture across kidney function strata (eGFR <60 vs. ≥60 mL/min/1.73 m²²). Survey-weighted anemia prevalence, predictive performance, SHapley Additive exPlanations (SHAP) and differential correlation networks were assessed, with all-cause mortality evaluated through National Death Index linkage. Anemia prevalence was substantially higher among participants with reduced kidney function, affecting 25.7% of men and 23.7% of women, compared with 3.5% and 8.8%, respectively, among those with preserved function. Prevalence reached 41.1% among non-Hispanic Black adults with reduced kidney function. Predictive discrimination was lower among participants with reduced kidney function, with greater contributions from creatinine, blood urea nitrogen, albumin, albuminuria and phosphate. Crude three-year mortality was highest among participants with both anemia and reduced kidney function (24.2%). These findings demonstrate distinct demographic, predictive and biomarker correlation patterns across kidney function categories, highlighting the importance of contextual interpretation when assessing anemia in CKD.

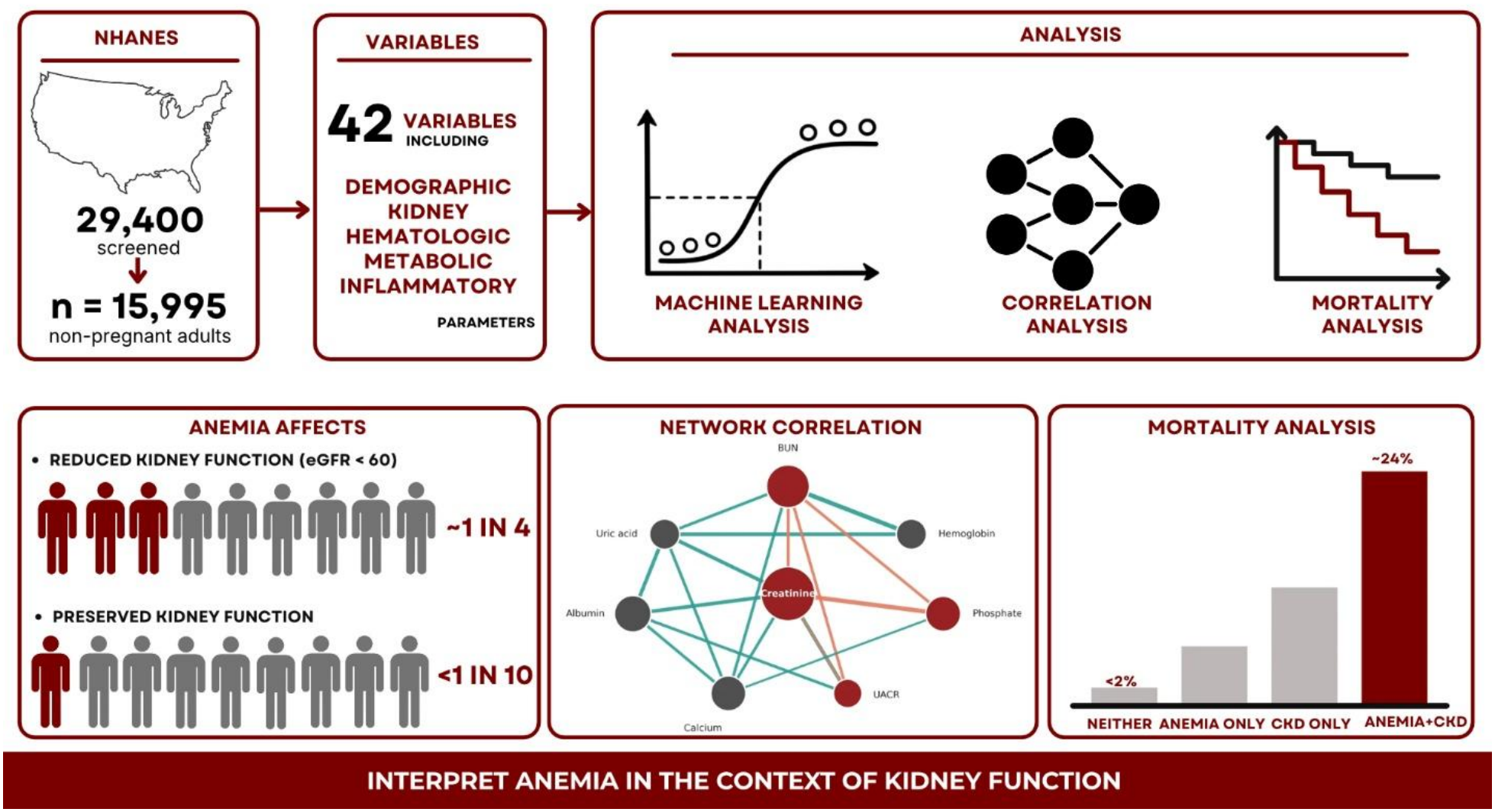
Graphical Abstract.

## 1. Introduction

Anemia and Chronic Kidney Disease (CKD) are major global health concerns that frequently coexist, with anemia affecting an estimated 1.92 billion people worldwide (24.3% of the population) in 2021 and CKD affecting approximately 788 million adults in 2023. CKD now accounts for one death every twenty seconds worldwide.^1–5^ The coexistence of anemia and CKD is associated with adverse clinical outcomes, including impaired quality of life, cardiovascular events, kidney failure, and mortality.

Anemia in CKD arises from a hierarchy of overlapping mechanisms. Relative erythropoietin deficiency is the principal driver, and iron deficiency, inflammation, shortened erythrocyte survival, blood loss and nutritional deficiencies act as secondary contributors that modify its severity. Increased hepcidin production and reduced renal clearance can restrict iron availability for erythropoiesis despite adequate or elevated iron stores. Diabetes, hypoalbuminemia, and disturbances in mineral metabolism may further contribute to differences in anemia prevalence and severity. For example, anemia is more prevalent in diabetic than in non-diabetic patients at comparable levels of kidney function, and higher serum phosphate and fibroblast growth factor 23 are independently associated with anemia.^6–10^ These overlapping processes complicate the interpretation of routine laboratory measurements and may alter the relationships between hemoglobin and other clinical biomarkers.

Iron biomarkers are particularly sensitive to clinical context. Ferritin increases during inflammation and may not accurately reflect iron stores, while transferrin saturation varies with inflammatory activity and other physiological factors. In addition, creatinine-based eGFR is influenced by age, muscle mass, and nutritional status. Differences in hemoglobin distributions, comorbidities and CKD progression across racial and ethnic groups further complicate comparisons of anemia prevalence.^11–13^ These factors support the need to evaluate anemia in relation to the broader clinical and biochemical profile rather than individual biomarkers alone.

Despite extensive research, anemia in CKD has primarily been studied in terms of prevalence, severity, and clinical outcomes. Epidemiological studies have generally examined kidney function as a covariate, while machine learning studies have focused on CKD progression and hemoglobin prediction However, whether the predictive determinants of anemia and their interrelationships differ across kidney function categories remains insufficiently investigated.

In Part I of this series, we examined iron biomarker discordance among 5,066 NHANES participants and showed that relationships between ferritin, TSAT and sTfR varied across demographic and clinical subgroups. Biomarker interpretation was thus shown to depend on the clinical context in which it is measured.^14^ CKD is perhaps the most consequential example of such context, as erythropoietin deficiency, inflammation, iron-restricted erythropoiesis and metabolic comorbidity all converge within it. We analyzed 15,995 non-pregnant adults from NHANES 2013–2018, using the 2021 CKD Epidemiology Collaboration creatinine equation to classify participants into preserved (Estimated glomerular filtration rate (eGFR) ≥ 60 mL/min/1.73 m²) and reduced (eGFR < 60 mL/min/1.73 m²) kidney function groups.

We aimed to estimate anemia prevalence across demographic and clinical subgroups, compare the discrimination and SHAP-derived attribution profiles of four machine learning classifiers with and without complete blood count indices, quantify differences in biomarker correlation structures and describe all-cause mortality across joint categories of anemia and kidney function. We hypothesized that these analyses would identify differences in the demographic distribution, predictive determinants, and biomarker relationships of anemia across kidney function categories. Together with Part I, which examined physiological context, and Part III, which explores data context in thalassemia screening,^15^ this study constitutes the disease-context component of the Context-Aware Hematological Intelligence series.

## 2. Materials and Methods

### 2.1. Data Sources

Data for this investigation were obtained from NHANES, a population-based health surveillance programme conducted by the NCHS in the United States. The survey integrates information from participant interviews, physical examinations, and biochemical assessments, using a stratified, multistage sampling framework designed to represent the US civilian population not residing in institutional settings. Information regarding survey procedures, sampling methodology, and data access is available through the NCHS NHANES portal (https://www.cdc.gov/nchs/nhanes/irba98.htm). This study used publicly available, de-identified data; therefore, ethical approval and informed consent were not required.

### 2.2. Study Design and Population

The cross-sectional analyses have been undertaken in accordance with the previous examination. We excluded 11,439 individuals under 18 years of age and 190 women who reported being pregnant at the time of examination. Participants with missing serum creatinine values, which precluded eGFR calculation, were further excluded (n = 1,776), yielding a final analytic sample of 15,995 adults. A participant flow diagram is presented in Figure 1.

**Figure 1.**
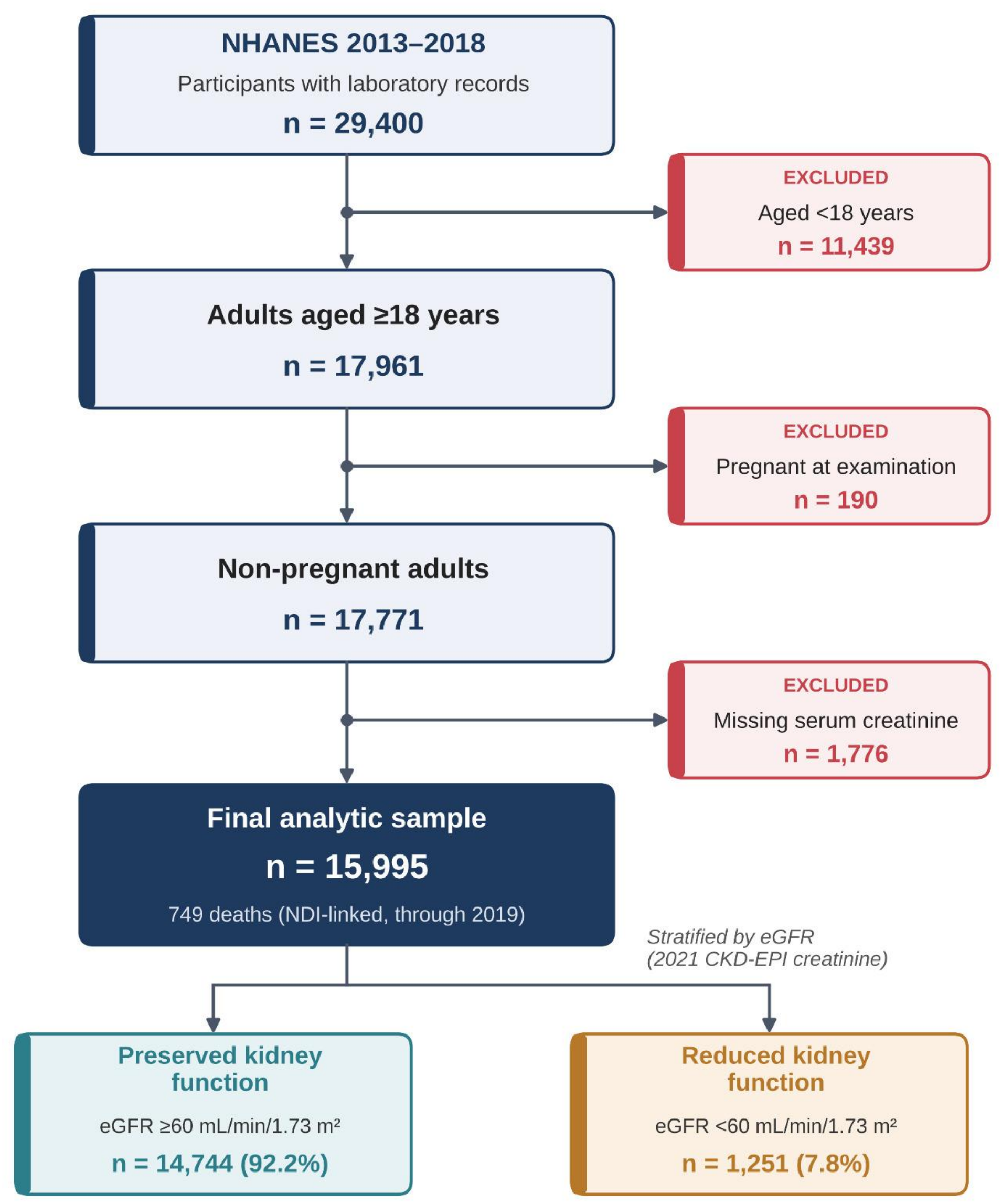
Flowchart of participant selection from NHANES 2013–2018. The final analytic sample (n = 15,995) was stratified by kidney function into a chronic kidney disease (CKD) cohort (eGFR < 60 mL/min/1.73 m²) and a preserved kidney function cohort (eGFR ≥ 60 mL/min/1.73 m²).

### 2.3. Laboratory Design and Covariates

Serum creatinine (LBXSCR) was obtained from NHANES laboratory files and used for eGFR calculation. Hemoglobin concentration was used to define anemia status. Additional biomarkers retrieved included serum ferritin, complete blood count indices, glycated hemoglobin (HbA1c), fasting glucose, lipid panel (total cholesterol, HDL (high-density lipid), LDL (low-density lipid), triglycerides), high-sensitivity C-reactive protein (hsCRP), vitamin D metabolites, vitamin B12, folate, serum iron, uric acid, serum albumin, blood urea nitrogen, serum phosphate, serum calcium, and fasting insulin. Body mass index (BMI) was derived from NHANES examination files. Covariates included age, sex, and race/ethnicity.

Mortality data were linked from the NCHS National Death Index public-use files (follow-up through 2019), providing vital status for all three cycles. A total of 749 deaths were identified in the final analytic sample; survival analyses included the 15,914 participants with complete follow-up data (744 deaths).

### 2.4. Definitions

Estimated glomerular filtration rate (eGFR), was calculated using the 2021 Chronic Kidney Disease Epidemiology Collaboration (CKD-EPI) creatinine formula. Participants were stratified into preserved kidney function (eGFR ≥ 60 mL/min/1.73 m²) and reduced kidney function (eGFR < 60 mL/min/1.73 m²), the latter corresponding to CKD stage 3 and above per KDIGO criteria.

Anemia was defined by World Health Organization criteria as hemoglobin levels below 13 g/dL in men and below 12 g/dL in women. Diabetes mellitus was characterized by glycated hemoglobin (HbA1c) levels of ≥ 6.5%, in accordance with the diagnostic criteria established by the American Diabetes Association.

Participants were classified into CKD and non-CKD groups for subgroup analyses according to their eGFR status.

### 2.5. Statistical and Machine Learning Analysis

Survey-weighted anemia prevalence was estimated using the R survey package, incorporating NHANES complex sample design variables (primary sampling units, strata) and a 6-year MEC examination weight derived by dividing the 2-year weight by three, consistent with NCHS guidelines for combining multiple cycles.

To characterize differential biomarker relationships by kidney function status, Pearson correlation matrices were computed separately for the low and high eGFR groups. A differential correlation network was constructed by retaining biomarker pairs whose correlation differed by an absolute magnitude of ≥ 0.2 between groups. Biomarker rewiring scores were thus defined as the number of relationships significantly altered between eGFR strata, derived from 1,000 bootstrap resamples.

Predictive models for anemia were developed for logistic regression, random forest, XGBoost and support vector machine (SVM) classifiers, evaluated within the CKD and preserved kidney function subgroups. Model performance was assessed by area under the receiver operating characteristic curve (AUC), estimated via 10-fold stratified cross-validation. Feature importance was assessed using SHAP (SHapley Additive exPlanations) values applied to the random forest classifier. Machine learning analyses were conducted in Python 3.11 using *scikit-learn,*^16^ *s*cipy, ^17^ *networkx*, and *shap.* ^18^ Weighted prevalence analyses were conducted in R using the *survey* and *dplyr* packages.

### 2.6. Mortality and Survival Analysis

Mortality outcomes were obtained through linkage with the National Center for Health Statistics (NCHS) National Death Index public-use mortality files, with follow-up through December 31, 2019. Vital status was available for all included NHANES cycles, and a total of 749 deaths were identified within the final analytic cohort.

To evaluate the prognostic impact of combined CKD and anemia status, participants were categorized into four mutually exclusive groups: neither condition (reference), anemia alone, CKD alone, and CKD with anemia. Kaplan–Meier survival curves were generated to estimate cumulative mortality at one and three years following examination.^19^ Unweighted Kaplan–Meier estimates were used to describe cumulative mortality at one and three years, and differences between groups were assessed using the log-rank test. Hazard ratios were estimated using Cox proportional hazards models adjusted for age and sex.^20^

## 3. Results

### 3.1. Demographic Patterns in Anemia Prevalence by eGFR Stratum (Table 1)

#### 3.1.1. Sex

Among adults with normal kidney function, women demonstrated considerably higher anemia prevalence than men (8.8% vs. 3.5%), reflecting well-established physiological differences in hemoglobin regulation. This sex difference was markedly attenuated in the low eGFR group, where anemia prevalence increased to 25.7% in men and 23.7% in women, indicating a similarly high burden across sexes.

**Table 1.** Survey-weighted prevalence of anemia across demographic and clinical subgroups, stratified by kidney function status in NHANES participants. Prevalence estimates are presented with 95% confidence intervals.

| **Category** | **Subgroup** | **eGFR group** | **N** | **Prevalence (%)** | **95% CI** |
|---|---|---|---|---|---|
| **Sex** | Men | High | 7158 | 3.46 | 2.91–4.02 |
|  | Women | High | 7586 | 8.83 | 7.74–9.92 |
|  | Men | Low | 601 | 25.70 | 21.29–30.11 |
|  | Women | Low | 650 | 23.73 | 19.14–28.32 |
| **Age** | ≥60 | High | 4208 | 6.71 | 5.77–7.66 |
|  | 18–40 | High | 5593 | 5.52 | 4.69–6.35 |
|  | 40–60 | High | 4943 | 6.56 | 5.43–7.69 |
|  | ≥60 | Low | 1082 | 25.33 | 21.40–29.26 |
|  | 18–40 | Low | 26 | 16.93 | 3.05–30.81 |
|  | 40–60 | Low | 143 | 21.38 | 15.21–27.56 |
| **Race/ethnicity** | Mexican American | High | 2363 | 6.93 | 5.70–8.17 |
|  | NH Asian | High | 1914 | 7.67 | 6.40–8.93 |
|  | NH Black | High | 2929 | 17.58 | 15.80–19.37 |
|  | NH White | High | 5320 | 3.96 | 3.24–4.67 |
|  | Other Hispanic | High | 1608 | 7.99 | 6.17–9.82 |
|  | Mexican American | Low | 109 | 28.49 | 19.41–37.57 |
|  | NH Asian | Low | 55 | 35.16 | 22.81–47.50 |
|  | NH Black | Low | 396 | 41.10 | 36.07–46.12 |
|  | NH White | Low | 591 | 19.58 | 15.32–23.84 |
|  | Other Hispanic | Low | 70 | 30.82 | 18.09–43.55 |
| **Diabetes** | Women, diabetes | High | 780 | 10.79 | 8.00–13.59 |
|  | Women, no diabetes | High | 6800 | 8.68 | 7.52–9.85 |
|  | Men, diabetes | High | 864 | 7.67 | 5.10–10.24 |
|  | Men, no diabetes | High | 6290 | 3.01 | 2.51–3.52 |
|  | Women, diabetes | Low | 164 | 34.92 | 25.24–44.60 |
|  | Women, no diabetes | Low | 483 | 20.81 | 16.20–25.41 |
|  | Men, diabetes | Low | 193 | 33.33 | 23.04–43.61 |
|  | Men, no diabetes | Low | 408 | 22.31 | 18.42–26.20 |
| **CRP** | Women (CRP > 3) | High | 2056 | 9.98 | 8.12–11.83 |
|  | Women (CRP ≤ 3) | High | 2856 | 7.72 | 6.29–9.15 |
|  | Men (CRP > 3) | High | 1372 | 5.97 | 4.35–7.60 |
|  | Men (CRP ≤ 3) | High | 3294 | 2.24 | 1.75–2.72 |
|  | Women (CRP > 3) | Low | 190 | 29.03 | 21.27–36.79 |
|  | Women (CRP ≤ 3) | Low | 231 | 20.81 | 14.86–26.76 |
|  | Men (CRP > 3) | Low | 188 | 32.47 | 24.54–40.41 |
|  | Men (CRP ≤ 3) | Low | 209 | 23.36 | 15.86–30.86 |
| **BMI** | Men (<25) | High | 1997 | 4.60 | 3.42–5.78 |
|  | Men (≥30) | High | 2478 | 1.92 | 1.32–2.51 |
|  | Men (25–30) | High | 2590 | 3.81 | 2.95–4.67 |
|  | Women (<25) | High | 2300 | 7.46 | 6.08–8.85 |
|  | Women (≥30) | High | 3180 | 10.81 | 9.27–12.35 |
|  | Women (25–30) | High | 2024 | 7.18 | 5.76–8.60 |
|  | Men (<25) | Low | 129 | 34.45 | 24.57–44.32 |
|  | Men (≥30) | Low | 242 | 23.95 | 18.56–29.35 |
|  | Men (25–30) | Low | 216 | 22.61 | 15.49–29.73 |
|  | Women (<25) | Low | 131 | 23.32 | 14.85–31.79 |
|  | Women (≥30) | Low | 309 | 24.87 | 17.59–32.16 |
|  | Women (25–30) | Low | 190 | 20.05 | 15.29–24.81 |

#### 3.1.2. Race and Ethnicity

Racial and ethnic differences in anemia prevalence were prominent across both eGFR strata. Among participants with preserved kidney function, non-Hispanic Black adults had the highest prevalence (17.6%), compared to 4.0% among non-Hispanic White adults. In the low eGFR group, anemia prevalence increased across all racial and ethnic groups and was highest among non-Hispanic Black participants (41.1%), followed by non-Hispanic Asian (35.2%) and Other Hispanic (30.8%) participants. Non-Hispanic White participants with low eGFR had the lowest prevalence (19.6%).

#### 3.1.3. Age

In adults with preserved kidney function, age-related differences in anemia prevalence were modest, and confidence intervals overlapped substantially across all three groups (5.5%, 6.6%, and 6.7% for ages 18–40, 40–60, and ≥60 years, respectively), indicating only a subtle age gradient in this stratum. In the low eGFR group, the youngest subgroup (18–40 years, n = 26) produced an estimate of 16.9%, but with a confidence interval spanning 3.1–30.8%, rendering it uninformative. Among older adults with low eGFR, prevalence rose from 21.4% (40–60 years) to 25.3% (≥60 years), with partially overlapping intervals suggesting a trend that does not reach clear significance.

#### 3.1.4. BMI and Diabetes

Among participants with diabetes, anemia prevalence was markedly elevated in the low eGFR group, reaching 34.9% in women and 33.3% in men, compared to 20.8% and 22.3%, respectively, in those without diabetes. BMI patterns were less consistent; in men with preserved kidney function, anemia prevalence was paradoxically highest in the lowest BMI category (4.6% vs. 1.9% in obesity). This trend, however, was not observed in women, with obese women showing the highest prevalence (10.8%). Nevertheless, across all BMI categories and sexes, anemia prevalence was consistently higher in the low eGFR group than in the high eGFR group (2.3– to 12.5-fold), suggesting that kidney dysfunction dominates anemia risk irrespective of body habitus.

#### 3.1.5. Inflammation

Among men with preserved kidney function, elevated CRP (>3 mg/L) was associated with nearly threefold higher anemia prevalence compared to low CRP (6.0% vs. 2.2%), with non-overlapping intervals. The female high-eGFR comparison was directionally consistent, but the intervals overlapped (10.0% vs. 7.7%). In the low eGFR group, CRP-stratified differences were consistent in direction, ranging from approximately 8 to 9 percentage points in both sexes, but confidence intervals overlapped in all comparisons, precluding firm conclusions about the incremental contribution of inflammation within the CKD spectrum.

### 3.2. Machine Learning Classification of Anemia and Feature Importance

To quantify the predictive utility of non-CBC biomarkers of anemia across kidney function strata, four supervised classifiers (logistic regression, random forest, XGBoost and support vector machine) were evaluated using 10-fold stratified cross-validation, separately within preserved kidney function (eGFR ≥ 60) and CKD (eGFR < 60) groups. Complete blood count (CBC) indices were excluded from all models to isolate metabolic, nutritional and biochemical predictive signal. Model predictions were interpreted using SHAP (SHapley Additive exPlanations) values derived from random forest classifiers trained independently within each group.

#### 3.2.1. Predictive Performance

In the preserved kidney function group, all four classifiers achieved good discrimination, with mean AUCs ranging from 0.81 to 0.85 (XGBoost 0.85 ± 0.02; random forest 0.85 ± 0.01; logistic regression 0.84 ± 0.02; SVM 0.81 ± 0.01; mean ± SD across folds) (Figure 2a). Discrimination was lower and more variable in the CKD group, with AUCs ranging from 0.73 to 0.77 (random forest 0.77 ± 0.03; logistic regression 0.77 ± 0.04; SVM 0.77 ± 0.03; XGBoost 0.73 ± 0.04). Non-hematological biomarkers therefore carried considerable predictive signal for anemia in both strata, although this signal was weaker in CKD.

**Figure 2.**
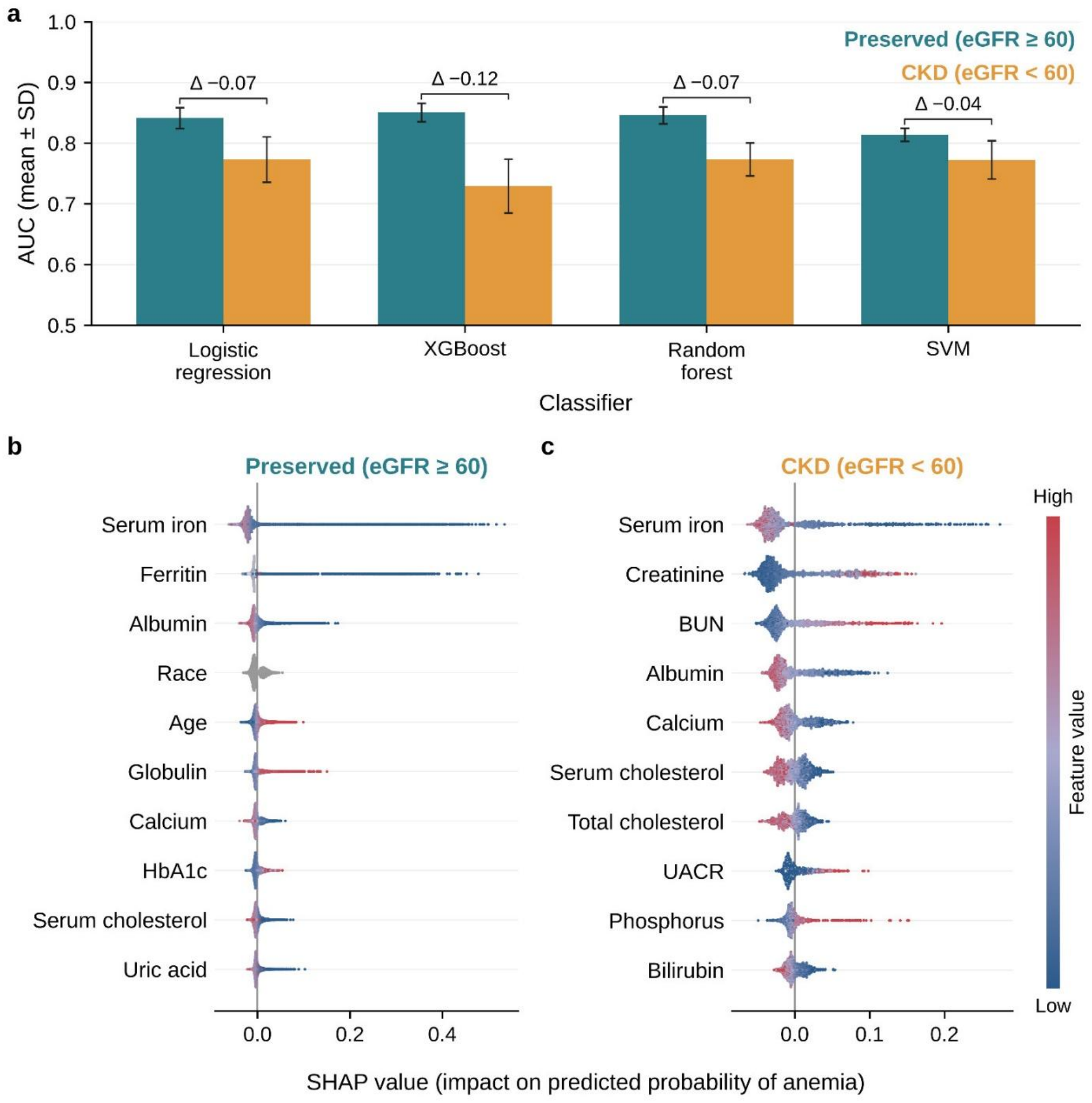
Prediction of anemia from non-hematological biomarkers across kidney function strata. **a**. Mean AUC (± SD across 10 stratified cross-validation folds) of four classifiers in participants with preserved kidney function (eGFR ≥ 60 mL/min/1.73 m²; teal) and CKD (eGFR < 60 mL/min/1.73 m²; amber). Values above each pair indicate the difference in AUC in CKD. (**b. c.**) SHAP bee-swarm plots of the ten most influential predictors from random forest classifiers in the **b.** preserved kidney function and **c.** CKD groups, computed on held-out cross-validation folds. Each point represents one participant, colored by feature value. Light gray points indicate unmeasured (imputed) values, and race is shown as a single combined variable.

Linear and non-linear classifiers performed comparably. In the preserved group, logistic regression came within 0.01 AUC of the best ensemble model, and in the CKD group it matched random forest and outperformed XGBoost. This suggests that most of the predictive signal in this feature space is recoverable by linear models and does not depend critically on non-linear learners.

#### 3.2.2. SHAP Feature Importance

In the preserved kidney function group (random forest AUC 0.85), serum iron and ferritin were the dominant predictors, with high values consistently associated with reduced anemia probability. Serum albumin, race/ethnicity, age, uric acid, and calcium contributed secondarily (Figure 2b).

In the CKD group (random forest AUC 0.77), the importance profile reorganized substantially (Figure 2c). Although serum iron retained one of the top positions, creatinine and BUN emerged as major contributors, alongside serum albumin, UACR, and serum phosphate. Higher creatinine and BUN were associated with increased anemia probability, whereas higher albumin was associated with reduced probability. The predictive architecture thus shifted from an iron-centered signature to one distributed across uremic retention, nutritional depletion and mineral dysregulation, reflecting the broader complexity of renal anemia.

### 3.3. Correlation and Network Analysis

To examine whether relationships among biomarkers differed by kidney function, Pearson correlation matrices were computed separately within the preserved kidney function and CKD groups. A targeted panel of nine biomarkers was examined first, comprising renal markers (creatinine, BUN, UACR), erythrocyte and iron markers (hemoglobin, hematocrit, MCV, RDW, ferritin) and an inflammatory marker (hsCRP). Differential network analysis was then extended to 42 biomarkers, retaining biomarker pairs whose correlation differed between strata by |Δr| ≥ 0.2. Rewiring scores were defined as the number of such altered relationships per biomarker, and their stability was assessed across 1,000 bootstrap resamples.

#### 3.3.1. Pairwise Correlation Shifts

The largest change within the targeted panel involved the creatinine–hemoglobin relationship (Figure 3a). In participants with preserved kidney function, creatinine and hemoglobin were positively correlated (r = 0.385), whereas the correlation was negative in CKD (r = −0.190). Creatinine was also more closely associated with markers of kidney damage and iron storage in CKD. Its correlation with UACR was negligible in the preserved group (r = −0.008) but moderate in CKD (r = 0.415), and its correlation with ferritin increased from r = 0.294 to r = 0.579.

**Figure 3.**
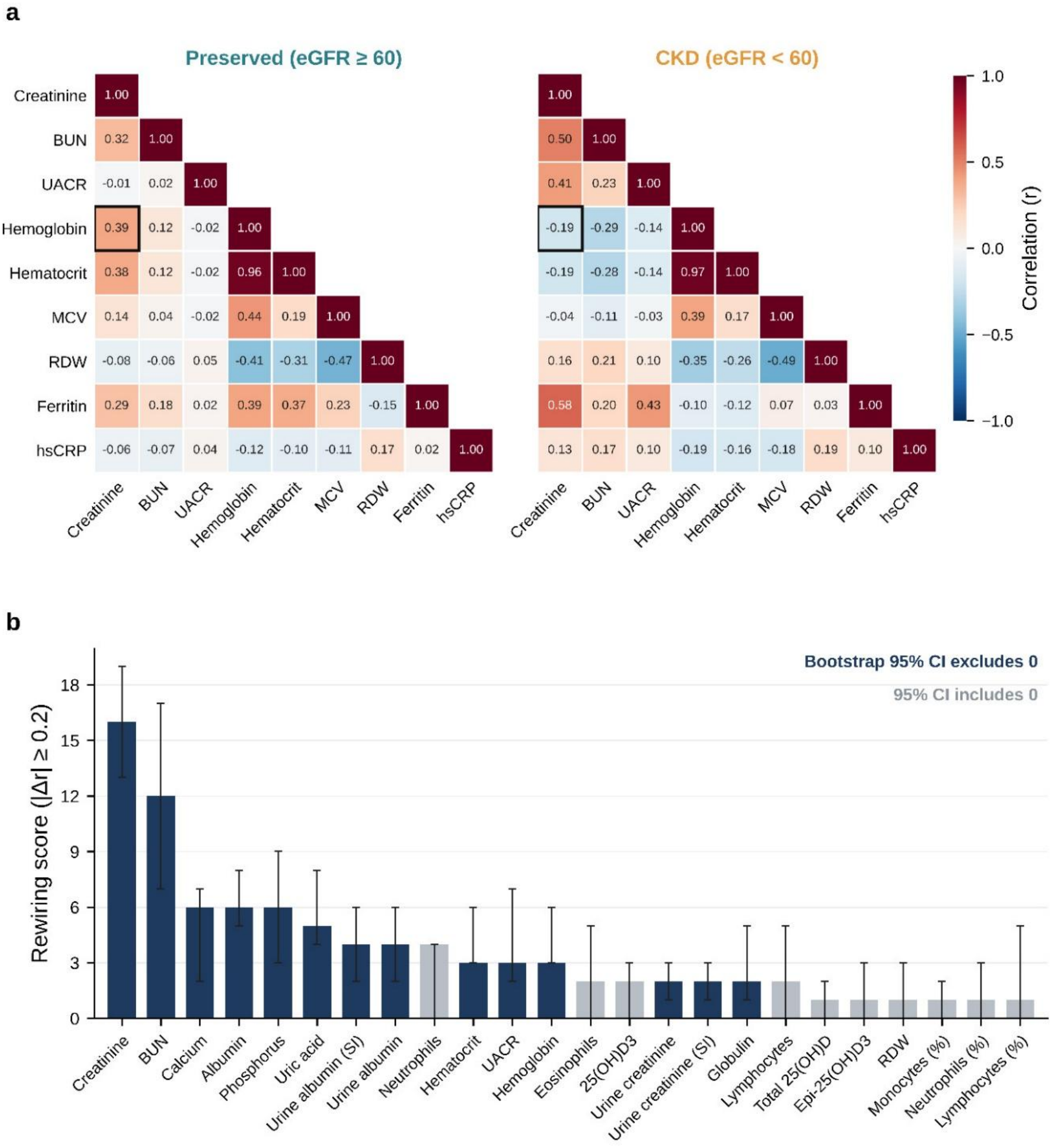
Kidney function–dependent remodeling of biomarker correlations. **a**. Pairwise correlations among renal, erythrocyte, iron and inflammatory markers in participants with preserved kidney function (eGFR ≥ 60 mL/min/1.73 m²) and CKD (eGFR < 60 mL/min/1.73 m²). The outlined cell marks the creatinine–hemoglobin correlation, which reverses sign between strata. **b**. Rewiring scores for biomarkers with at least one correlation differing by |Δr| ≥ 0.2 between strata, out of 42 biomarkers analyzed. Error bars show bootstrap 95% confidence intervals from 1,000 resamples; dark bars indicate intervals excluding zero.

Not all relationships changed. Hemoglobin and hematocrit remained almost perfectly correlated in both groups (r ≈ 0.97), and the inverse MCV–RDW relationship was similar across strata (r ≈ −0.49). Because these indices are closely linked by red cell physiology, their stability suggests that the shifts observed elsewhere were not simply a general artifact of stratifying the cohort.

#### 3.3.2. Network-Level Remodeling

Across the 42 biomarkers analyzed, 18 (42.9%) had at least one correlation that changed by |Δr| ≥ 0.2 between strata, while the remaining 24 showed no change above this threshold (Figure 3b). Rewiring was concentrated among renal markers. Creatinine had the highest rewiring score (16), followed by BUN (12), while albumin, phosphorus and calcium each had a score of 6. Urinary albumin markers were also among the rewired biomarkers. Because kidney function strata were defined using creatinine-based eGFR, part of the rewiring observed for creatinine and BUN is expected by construction. Whether the remaining shifts, including the reversal of the creatinine–hemoglobin correlation, persist after adjustment for sex and age is yet to be tested. These results therefore describe differences in biomarker co-variation rather than their underlying causes.

### 3.4. Mortality Analysis

Among 15,914 participants with linked mortality data, 744 deaths occurred over a median follow-up of 47 months. Cumulative mortality differed across the four groups (log-rank p < 0.001; Figure 4). Mortality was lowest among participants with neither condition (0.54% at one year; 1.88% at three years). It was higher among those with anemia alone (1.75% and 6.14%) and CKD alone (3.18% and 12.23%), and highest among those with both conditions (9.78% and 24.22%).

**Figure 4.**
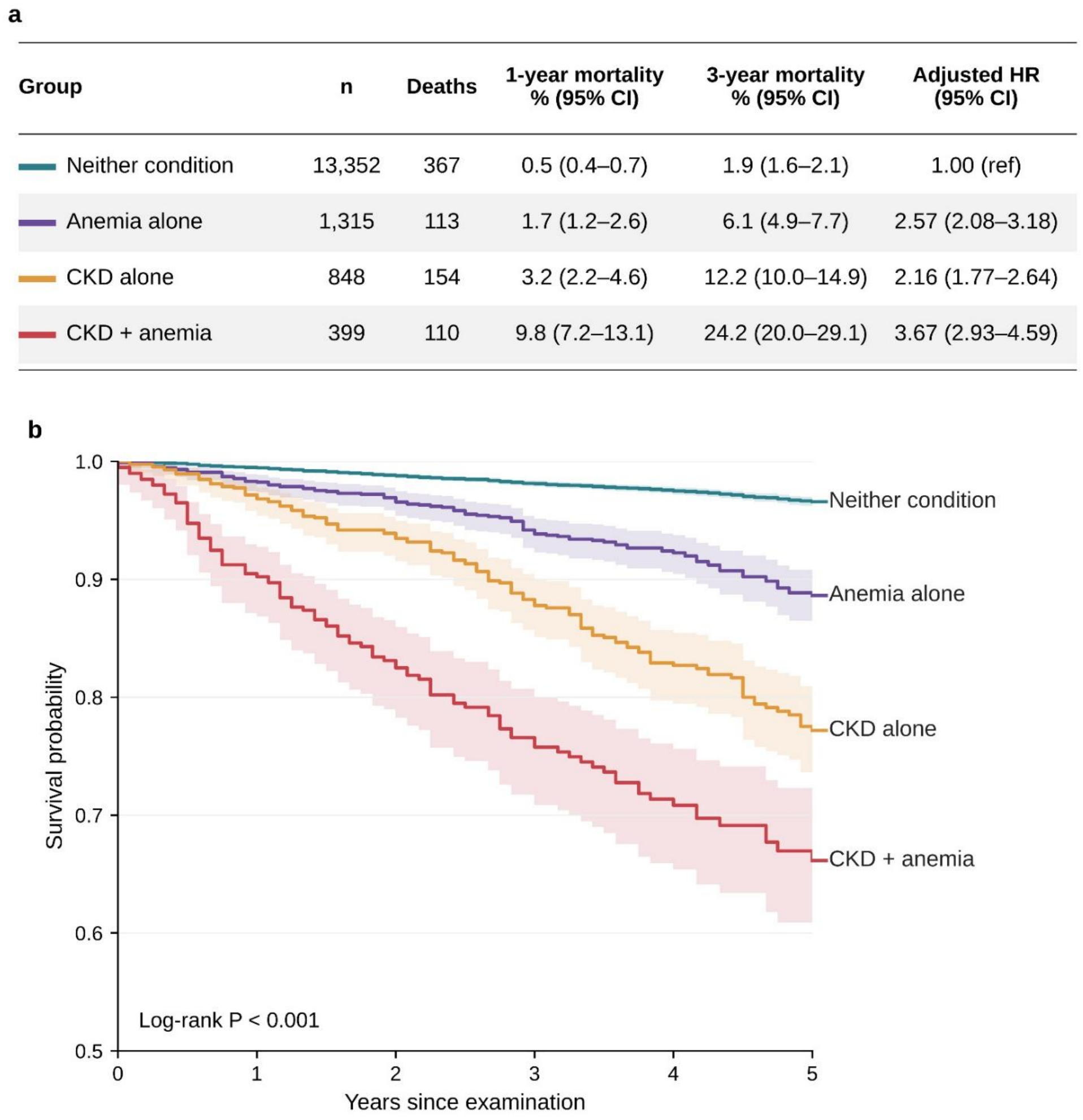
All-cause mortality by anemia and kidney function status among NHANES 2013–2018 participants, with follow-up through December 31, 2019. **a**. Number of participants, deaths, unweighted Kaplan–Meier estimates of 1– and 3-year mortality, and hazard ratios from a Cox proportional hazards model adjusted for age and sex (reference: neither condition). **b**. Kaplan–Meier survival curves for the four groups, shown to five years of follow-up; shaded bands indicate 95% confidence intervals. HR, hazard ratio; CI, confidence interval.

After adjustment for age and sex, mortality remained higher than in participants with neither condition for anemia alone (HR 2.57, 95% CI 2.08–3.18), CKD alone (HR 2.16, 95% CI 1.77–2.64) and CKD with anemia (HR 3.67, 95% CI 2.93–4.59). For the combined group, the hazard ratio varied over follow-up (proportional hazards test p = 0.001), and the reported estimate should therefore be interpreted as an average over the follow-up period.

## 4. Discussion

In this nationally representative sample of 15,995 US adults, anemia affected approximately one in four participants with reduced kidney function, compared with about one in twenty with preserved function. This estimate agrees with earlier NHANES analyses, including a weighted prevalence of 25.3% among adults with stage 3–5 non-dialysis CKD across 1999–2018,^2^ and with the graded decline in hemoglobin with falling kidney function first described in NHANES III.^21^ Beyond confirming this burden, our analyses show that the demographic distribution, predictive determinants, and biomarker relationships of anemia differ between kidney function strata. Participants with both conditions also had the highest mortality during follow-up.

Previous work on anemia in CKD has largely addressed prevalence, severity and outcomes, treating kidney function as an exposure or covariate. Machine learning studies in nephrology have focused mainly on detecting CKD itself or on predicting hemoglobin and treatment response in dialysis populations.^22–24^ To our knowledge, this is the first study to compare the predictive determinants and biomarker correlation structure of anemia across kidney function strata within the same population sample, combining survey-weighted prevalence, interpretable machine learning, differential correlation networks and linked mortality data.

The sex difference in anemia prevalence observed with preserved kidney function (8.8% in women vs. 3.5% in men) was less pronounced in the reduced kidney function group (23.7% vs. 25.7%). In the general population, the higher prevalence in women is often attributed to menstrual blood loss and lower iron stores. In CKD, mechanisms such as relative erythropoietin deficiency and hepcidin-mediated iron restriction are not specific to either sex, which could contribute to the smaller difference observed. The machine learning results may be compatible with this pattern. Serum iron and ferritin were the leading predictors in participants with preserved kidney function, whereas creatinine, BUN, albumin, UACR and phosphate contributed more in CKD.

Racial and ethnic differences in anemia prevalence were evident in both strata, with the highest prevalence among non-Hispanic Black adults (17.6% with preserved and 41.1% with reduced kidney function). Earlier national data have similarly shown more severe anemia among non-Hispanic Black adults with CKD.^25^ Several factors may contribute. Hemoglobin levels tend to be lower among Black adults even at comparable iron status, partly owing to a higher prevalence of α-thalassemia trait, so fixed hemoglobin thresholds may classify anemia differently across groups.^24^ Genetic variants in APOL1, which are more common among individuals of African ancestry, have been associated with faster CKD progression,^26^ and differences in access to anemia treatment have also been reported. These explanations are not mutually exclusive, and the cross-sectional design does not allow their relative contributions to be separated.

Among participants with reduced kidney function, anemia was more prevalent in those with diabetes than without, consistent with previous clinical findings.^27^ CRP-stratified differences were directionally consistent but imprecise, precluding firm conclusions about the additional contribution of inflammation. Non-hematological biomarkers discriminated anemia less accurately in CKD than in preserved kidney function, potentially reflecting unmeasured determinants such as erythropoietin and hepcidin. Within CKD, creatinine, BUN, albumin and phosphate emerged as relevant predictors, consistent with the contributions of kidney dysfunction, malnutrition–inflammation and mineral metabolism to anemia. Similar performance across modeling approaches suggests largely consistent predictive relationships, although SHAP values do not establish causality.

Mortality was highest among participants with both anemia and reduced kidney function, with a three-year cumulative mortality of 24.2% and an age– and sex-adjusted hazard ratio of 3.67. Anemia alone and CKD alone were associated with more comparable adjusted risks, suggesting that age contributed substantially to the higher crude mortality in CKD.^28,29^ Together, these findings highlight the prognostic burden of coexisting anemia and kidney dysfunction, potentially reflecting overlapping effects of impaired oxygen delivery, inflammation and vascular disease.

The results should be interpreted in light of several limitations. The cross-sectional design precludes causal inference, and kidney function was classified from a single creatinine-based eGFR without albuminuria or confirmation of chronicity. Pathways discussed above, including hepcidin-mediated iron restriction, erythropoietin deficiency and APOL1 genotype, could not be assessed directly, and menstrual blood loss was not captured. Ferritin and hsCRP were measured only in subsets of participants or survey cycles. Although prevalence estimates were survey-weighted, models were evaluated using 10-fold cross-validation, and stable erythrocyte correlations served as internal benchmarks; the machine learning models were not externally validated. Mortality estimates were adjusted for age and sex but remain susceptible to residual confounding by comorbidity, and follow-up was relatively short.

Taken together, these findings suggest that anemia does not look the same across the spectrum of kidney function: its distribution, predictors, biomarker relationships and prognosis all shift as kidney function declines. The same hemoglobin value may therefore carry a different meaning depending on the kidney behind it, reinforcing the central premise of this series that hematological markers are best interpreted in context. In Part I, inflammation weakened ferritin’s value as an anemia predictor^16^; here, reduced kidney function reorganized the predictor set as a whole, suggesting that disease context acts at a broader scale than physiological context alone.

## 5. Conclusion

In this nationally representative study of 15,995 US adults, anemia was substantially more prevalent among individuals with reduced kidney function (25.7% in men and 23.7% in women) than among those with preserved function. Prevalence was highest among non-Hispanic Black adults with reduced kidney function (41.1%) and diabetic participants with CKD. Anemia prediction was less accurate in CKD, with biomarkers shifting from iron-related markers toward indicators of kidney function and metabolism. Relationships between 18 of 42 biomarkers were altered, including a reversal in the creatinine–hemoglobin correlation. Coexisting anemia and reduced kidney function were associated with the highest mortality risk (HR 3.67; 95% CI 2.93–4.59). These findings highlight the distinct biological patterns and poor prognosis of anemia in CKD, emphasizing the need to interpret hematological markers alongside kidney function. Longitudinal studies and externally validated models are needed to improve risk stratification. Because such validation depends on the quality of the training data, Part III of this series examines how dataset composition and integrity limit model performance.

## Acknowledgment

AA acknowledges fellowship support from the Spandan Education and Research Foundation Charitable Trust, West Bengal, India. PC gratefully acknowledges Prof. U. Deva Priyakumar and IHub-Data, IIIT Hyderabad, for their support and encouragement. The authors sincerely recognize Ms. Rosy Banerjee for her contributions in the preparation of this work and thank Mrs. Pritha Chatterjee for her valuable assistance. AI-assisted tools were used for drafting and language editing; all research direction, analyses and interpretation are the authors’ own. The authors reviewed and edited all content and take full responsibility for the work.

## Author Contributions

PC, NB and AA conceived the project. PC supervised the project. AA undertook literature review, model constructions and analyses. AA and PC wrote the manuscript. All authors read and approved the final version.

## Declaration and Competing Interests

The authors declare no conflicts of interest.

## Data Availability

This study used publicly available, de-identified data from the National Health and Nutrition Examination Survey (NHANES) 2013–2018 (ref 30) and the corresponding NCHS public-use Linked Mortality Files, with follow-up through December 31, 2019 (ref 31); https://www.cdc.gov/nchs/nhanes/irba98.htm. The analysis code is openly available at https://github.com/OmniHemEI/CKD.

## Funding

This work received no specific grant from any funding agency in the public, commercial or not-for-profit sectors. AA was supported by a fellowship from the Spandan Education and Research Foundation Charitable Trust, West Bengal, India.

## Notes

### Competing Interest Statement

The authors have declared no competing interest.

### Author Declarations

This study used publicly available, de-identified data from the National Health and Nutrition Examination Survey.

### Summary of Updates

This version of the manuscript has been revised to incorporate the newly assigned DOI in the manuscript citation and bibliographic information, to cite the remaining papers of this back-to-back series appropriately. The DOI has been added to the relevant citation details and manuscript PDF to ensure accurate identification and referencing of the preprint. No changes have been made to the scientific content, methodology, results, interpretation, or conclusions of the manuscript. The citations with the updated DOI are as follows: (14) Adhya, A.; Banerjee, N.; Chatterjee, P. Context-Aware Hematological Intelligence: I. Utility and Discordance of Iron Biomarkers in Anemia. medRxiv 2026. https://doi.org/10.64898/2026.12.16.26370629 (15) Adhya, A.; Banerjee, N.; Chatterjee, P. Context-Aware Hematological Intelligence: III. Biological Signal and Dataset Integrity Bound the Discrimination of Thalassemia from Routine Blood Counts. medRxiv 2026. https://doi.org/10.64898/2026.12.16.26370635.

